# Confidence in submitting incident reports: a missing dimension in the assessment of patient safety culture

**DOI:** 10.64898/2026.12.28.26371610

**Authors:** Nabeel Qureshi, Falisha F. Kanji, Sephanie Coxe, Sungjin Kim, Carl T. Berdahl, Brandon T. Truong, Andrew J. Henreid, Johan Carrascoza-Bolanos, Edward G. Seferian, Tara N. Cohen, Bernice L. Coleman, Donna Leang, Pamela Roberts, Teryl K. Nuckols

## Abstract

**Background:** Incident reporting systems depend on frontline clinicians to recognize safety events and submit useful reports. Prior research has focused on attitudes toward reporting, with less attention to the confidence clinicians have in submitting incident reports. This analysis sought to examine, for nurses, confidence and associations between confidence, attitudes, and incident reporting practices.

**Methods:** The study surveyed nurses on 20 nursing units at an academic medical center in Los Angeles, California in 2022 to 2024. Two novel items addressed confidence in knowing when to submit a report and what information to include in the narrative. Six items addressed attitudes toward incident reporting culture, adapted from the AHRQ Hospital Survey on Patient Safety v.2.0. In unadjusted analyses, we compared and assessed correlations between confidence scores and attitude scores. Using multivariable logistic regression, we examined whether confidence (two individual items) and attitudes (average of six items) were associated with self-described reporting in the preceding six months.

**Results:** Among 2,160 eligible nurses, 651 completed the survey (30.1%). Confidence in knowing when to report (mean=3.6/5, standard deviation [SD]=0.86) and what to include (mean=3.5/5, SD=0.91) were less favorable than their attitudes toward reporting culture (average of six items=4.2/5, all p<0.001). Confidence scores and attitude scores were weakly correlated (rho=0.18 to 0.28; all p<0.001). In multivariable analyses, self-described submission of at least one report was associated with confidence in when to report (odds ratio (OR)=1.38, 95% confidence interval (CI): 1.08 to 1.76, p=0.009) and what to include (OR=1.40, 95% CI: 1.12 to 1.76, p=0.004), but not with attitudes (OR=0.90, 95% CI: 0.72 to 1.13, p=0.374).

**Conclusions:** Confidence in submitting incident reports is a novel and potentially important dimension of the culture of patient safety on hospital nursing units.

**KEY MESSAGES:**

- **What is already known on this topic –** To understand the culture of incident reporting in hospitals, existing survey instruments have primarily focused on clinicians’ attitudes toward reporting and have overlooked the role of confidence in submitting incident reports.
- **What this study adds –** In surveys of nurses on 20 hospital nursing units, we found that confidence in when to submit a report and what to include in the report narrative were distinct dimensions from attitudes toward reporting culture, and that confidence was associated with 38-40% greater odds of submitting at least one incident report in the prior six months, whereas attitudes toward reporting culture were not.
- **How this study might affect research, practice or policy –** Confidence in submitting incident reports is an important but overlooked dimension of understanding hospitals’ culture of patient safety around incident reporting. Future work is needed to assess the value of adding confidence to surveys on hospitals’ culture of patient safety and of increasing nurses’ confidence and skill in when to report and what information to include.

## INTRODUCTION

Hospitals employ incident reporting systems to detect patient safety events, and thereby support positive safety practices and cultures in their hospitals.^1–3^ For these reporting systems to function, front-line clinicians must trust and believe in the effectiveness of the incident reporting process, and then report events that safety leaders can use to change systems of care and safety practices.^4, 5^ Despite the widespread use of incident reporting systems, hospitals report low and variable levels of reporting and the reports typically lack the detailed information about contributing work-system factors necessary to take action to improve safety.^6–12^

In practice, nurses file most incident reports, submitting thousands per hospital per year, but in research studies they often convey doubt about the reporting process.^11–13^ Nurses cite several barriers, including concerns about potential punishment or retribution, uncertainty about whether incidents lead to improvements in safety, and frustration with a lack of feedback to reporters and other staff after an incident has been submitted.^14–18^ These unfavorable attitudes may limit whether a nurse chooses to report an incident, and if they do report an incident, whether they will provide the necessary detail to address the situation. Widely used instruments for studying patient safety culture in hospitals consider certain attitudes toward incident reporting such as the ability to speak up, institutional responses, and non-punitive approaches to errors and adverse events.^19–24^

Yet front-line clinicians’ confidence in submitting incident reports may also influence reporting practices. Clinicians need to believe in their own ability to identify a reportable incident and to submit a report that could lead to improvements in safety practices. The degree to which nurses believe they know when to report and what to describe within the report is uncertain.^1, 13, 15^ Moreover, despite ongoing efforts to promote incident reporting in hospitals, the relationships between nursing attitudes toward reporting, confidence in submitting reports, and reporting practices remain incompletely understood.

This study sought to describe nurses’ confidence in submitting incident reports and the relationships between this confidence, attitudes toward reporting culture, and practice of incident reporting on hospital nursing units. We hypothesized that more *favorable attitudes* and *greater confidence* in incident reporting would both be associated with a greater number of reports submitted. We focused on medication-related incidents because these are one of the most common types of safety events and occur on diverse types of nursing units.

## METHODS

The main analysis examined individual nurses’ confidence in submitting incident reports and their attitudes toward reporting culture on the nursing unit, and the associations of their confidence and attitudes with their self-described practice of reporting medication-related incidents. A secondary analysis examined confidence and attitudes aggregated across each nursing unit, and associations with observed incident reporting rates and the inclusion of contributing work-system factors in incident report narratives. This publication adheres to SQUIRE 2.0 and the STROBE Statement for reporting observational studies.^25, 26^

This study was a *post hoc* secondary, cross-sectional analysis of baseline conditions prior to a randomized trial testing the Safety Action Feedback and Engagement (SAFE) Loop, an intervention designed to improve incident reporting and medication safety.^27, 28^ The trial is registered at clinicaltrials.gov (NCT05381441).^29^

### Setting / Context

The study site was a large quaternary academic medical center in Los Angeles, California. The hospital uses several tools to support patient safety, including the RLDatix platform,^30^ an incident reporting platform used to report and review safety events referred to internally as “CS-SAFE.” The electronic reporting interface includes structured fields to capture incident characteristics (i.e., date, time, location, type of incident, stage in medication therapy, type of error, severity of harm, etc.) as well as unlimited space for a free-text narrative description of the incident. After submission, all reported incidents are reviewed by Assistant Nursing Managers on each nursing unit, who conduct follow-up review and investigation for higher-risk incidents or incidents that may have caused patient harm. Additionally, the hospital medication safety team (including physicians, pharmacists, nurses and other experts) reviews higher-priority incidents, assigns levels of harm, conducts investigations, and plans improvements. Nurses receive training on how to report a safety event at their employment onboarding and receive coaching while precepting with senior nurses upon assignment to a nursing unit.

The trial included 20 acute care nursing units in the hospital. The types of units included the emergency department; medical and surgical floor units, intensive care units, and peripartum units. Both adult and pediatric units were included. We excluded operating and procedure units, post-anesthesia units, and a small acute care unit involved in pilot testing an intervention to improve reporting.

### Population

Study populations included nurses and patients on the 20 nursing units during two study periods (period 1: February 14, 2022, to August 14, 2022; period 2: November 19, 2023, to December 15, 2024). For the main analysis based on study surveys, registered nurses (RNs) working at least 50% time on a given nursing unit were eligible to participate. For secondary analyses based on routinely collected data sources, all nurses and patients on study nursing units were included.

## Measures

### Nursing Unit Data

These included nursing unit characteristics related to type and size.

### Independent Variables

#### Confidence in Submitting Incident Reports

We created two novel survey items that addressed the individual respondent’s confidence in knowing: (1) when to complete an incident report for a medication safety event and (2) what information to include in an incident report for a medication safety event. Likert rating scales ranged from 1 to 5, with 5 reflecting the most favorable response. We refined the novel items through cognitive testing with five nurses from a nursing unit that was excluded from the present analysis. See **Appendix Table 1**.

**Table 1:** Characteristics of Nursing Units.

| **Characteristic** |  |  | **Eligible Units<br>(N = 20)** |
|---|---|---|---|
| Acuity of unit, N (%) |  |  |  |
|  | Floor |  | 12 (60%) |
|  | Intensive care |  | 5 (25%) |
|  | Mixed |  | 3 (15%) |
| Patient age group, N (%) |  |  |  |
|  | Adult |  | 18 (90%) |
|  | Pediatric |  | 2 (10%) |
| Type of care, N (%) |  |  |  |
|  | Medical |  | 11 (55%) |
|  |  | General | 6 (30%) |
|  |  | Cardiac | 4 (20%) |
|  |  | Oncology | 1 (5%) |
|  | Surgical or med/surg |  | 6 (30%) |
|  |  | Cardiac and transplant | 1 (5%) |
|  |  | Orthopaedics | 1 (5%) |
|  |  | General surgery and trauma | 2 (10%) |
|  |  | Neurosurgery and spine | 2 (10%) |
|  | Obstetrics and peripartum |  | 2 (10%) |
|  | Emergency care |  | 1 (5%) |
| Nurses on unit, median (IQR) |  |  | 114<br>(100 – 121.5) |
| Beds-days of care during study period, median (IQR) |  |  | 8,099<br>(4,946.25; 10,849) |

For the main analysis, we used the two individual items at the respondent level (scale 1-5). In secondary analyses, we calculated a composite measure of “Confidence in Reporting” that reflected the percent positive responses (scores of 4 or 5) on the two individual items, pooled and averaged at the nursing unit level (scale 0-100%). The rating scale and methods for calculating the composite were derived from similar items in the Agency for Healthcare Research and Quality (AHRQ) Survey on Patient Safety Culture (SOPS) Hospital Survey version 2.0.^31^ AHRQ SOPS versions 1.0 and 2.0 have been extensively evaluated and widely used in U.S. hospitals to study patient safety culture in general including incident reporting.^19, 20, 22, 24, 32^

#### Attitudes Toward Reporting Culture

We adapted six survey items relevant to incident reporting from the AHRQ SOPS 2.0, with minor edits to emphasize reporting and medication safety (**Appendix Table 1**). We included all three items from the composite measure, “Communication about Error,” and both items from the composite measure, “Reporting Patient Safety Events.” In addition, we used an item on blame-free culture from the “Response to Error” composite measure. Rating scales were the same for the items on confidence in submitting incident reports. Other items from the AHRQ SOPS version 2.0 were less relevant and omitted to limit response burden.

In the main analysis, we used the scores for the six individual items at the respondent level (scale 1-5). We also created a new summary measure, “Attitudes Toward Reporting Culture,” that averaged the six AHRQ SOPS 2.0-derived items at the level of the individual survey respondent. For secondary analyses, we calculated the percent positive responses at the nursing unit level (scale 0-100%), as per the AHRQ SOPS version 2.0 approach.^31^ We did this for the two composite measures (“Communication about Error” and “Reporting Patient Safety Events”) and for the blame-free culture item.

### Dependent Variables

In the main analysis, we used a survey item on the number of incident reports that the individual respondent submitted in the past six months, adapted from the AHRQ SOPS 2.0 “Number of Events Reported” measure. Response options included none, one, two, three, and four or more. During analysis, we dichotomized this variable (any reports submitted, none).

For secondary analyses, we used two dependent variables calculated at the nursing unit level: (1) the incident reporting rate (the number of medication-related incident reports submitted per 1,000 patient days) and (2) the mean numbers of contributing factors described in incident report narratives, including contributing work-system factors and patient factors. To identify work-system factors, we employed the Human Factors Analysis and Classification System for Healthcare (HFACS-Healthcare).^7,33^ To identify patient factors, we relied on categories from prior work.^34^

### Data Collection

#### Nursing Unit Data

We collected administrative data on nursing unit characteristics, including the numbers of patient-days on each unit during the study periods.

### Nursing Surveys

The main analyses were based on surveys fielded on study nursing units during specific study periods. Surveys included a description of the study, an electronic informed consent form, and survey items, delivered via a Research Electronic Data Capture system (REDCap) link.^34, 35^ REDCap is a secure, HIPAA-compliant, web-based software platform designed to support data capture for research studies. We sent eligible nurses an email link to the survey, with two email reminders within an eight-week period. We also attended routine nursing unit huddles and visited the units at various times of day and days of the week to provide in-person reminders and access to a QR code link to the survey. Incentives included healthy snacks distributed on the unit and a lottery for a popular electronic device with one winner per nursing unit. Nurses could take the survey at their convenience. If a nurse partially completed a survey, we sent reminder emails asking nurses to complete the survey.

### Hospital Incident Reports

The secondary analyses at the nursing unit level used routinely collected incident reporting data. The research team obtained incident reports that were submitted by hospital staff on one of the 20 study nursing units and that addressed medication events. A team of four trained research coders assessed each incident report to confirm eligibility. Coders were trained in the HFACS-Healthcare taxonomy and study variables and supervised by a PhD-trained human factors expert (TC). For a random sample of 200 incident reports included in this analysis, coders demonstrated substantial agreement (pooled kappa=0.83). The full study team adjudicated any disagreements. After reviews were completed, we calculated numbers of work-system and patient factors per report.

### Data Analysis

#### Assessment of Survey-derived Variables at Respondent Level

##### Confidence in Submitting Incident Reports

First, we calculated mean scores and standard deviations for each survey item across individual nurse respondents.

##### Attitudes Toward Reporting Culture

We calculated means and standard deviations for each item, as above. Next, because we adapted parts of the AHRQ SOPS 2.0, rather than using the original instrument, we assessed the performance of survey items at the level of the individual nurse respondent. First, we ran correlations between individual items on attitudes towards incident reporting. We then performed a factor analysis to determine whether the six AHRQ SOPS 2.0-derived items reflected one or multiple concepts related to attitudes towards incident reporting, with the goal of reducing dimensionality, if possible. We used a factor loading of 0.5 to determine whether a survey item should be included in a factor, a common threshold to identify substantial item-factor relationships.^37^ We tested one, two, and three factor specifications. The single factor specification met the factor loading criteria and was most interpretable, as there was no item-factor crossover. These steps justified the use of the summary “Attitudes Toward Reporting Culture” measure averaged at the respondent level (see **Appendix Table 2**).

**Table 2:** Individual Nurses’ Self-described Confidence in Submitting Incident Reports, Attitudes Toward Reporting Culture, and Practice of Incident Reporting.

| **Survey Items** |  | **Mean (SD)** |
|---|---|---|
| **Confidence in Submitting Incident Reports, Based on Two Novel Items (scale 1-5, 5 = highest)** \* |  |  |
|  | **Confidence in When to Report:** How confident are you in knowing when to complete an incident report for a medication safety event? | 3.64 (0.86) |
|  | **Confidence in What to Include:** How confident are you in knowing what information to include when completing an incident report for a medication safety event? | 3.49 (0.91) |
| **Attitudes Toward Reporting Culture, Based on Six Items from AHRQ Survey on Patient Safety v. 2.0 (scale 1-5, 5 = highest)** † |  |  |
| **Items on Communication About Error:** ‡ |  |  |
|  | Nurses are informed about errors that happen in this unit. | 4.03 (1.03) |
|  | When errors happen in this unit, nurses discuss ways to prevent them from happening again. | 4.13 (1.08) |
|  | In this unit, nurses are informed about changes that are made based on incident reports. | 4.17 (1.03) |
| **Items on Reporting Patient Safety Events:** ‡ |  |  |
|  | When a mistake is caught and corrected before reaching the patient, how often is this reported using the incident reporting system? | 3.94 (1.10) |
|  | When a mistake reaches the patient and could have harmed the patient, but did not, how often is this reported using the incident reporting system? | 4.41 (0.87) |
| **Item on Blame-free Culture: ‡**<br>When staff make errors, this unit focuses on learning rather than blaming individuals. |  | 4.30 (0.94) |
| **Summary Measure for Attitudes Toward Reporting Culture** § |  | 4.20 (0.78) |
| **Self-described Incident Reporting Practice** |  | **Proportion** |
| **Item on Number of Events Reported, Analyzed as Proportion of Nurses Submitting at Least One Report:** †<br>In the last 6 months, how many medication safety events have you personally reported via the incident reporting system? ¶ |  | 0.20 |

**Notes**: All 12 pairwise comparisons between *confidence in when to report* or *confidence in what to include* measures and the six attitudes towards incident reporting measures were statistically significant (all p<0.001), and both pairwise comparisons between *confidence in when to report* or *confidence in what to include* measures and the summary measure for attitudes towards incident reporting were statistically significant (both p<0.001)
\* Response options: 1 – Not at all confident, 2 – Slightly confident, 3 – Moderately confident, 4 – Very confident, 5 – Extremely confident
† Items adapted from Agency for Healthcare Research and Quality (AHRQ) Survey on Patient Safety for Hospitals, Version 2.0 (SOPS 2.0) <sup>31</sup>
‡ Response options: 1 – Never, 2 – Rarely, 3 – Sometimes, 4 – Most of the time, 5 – Always
§ Based on the six individual items averaged at the level of the individual survey respondent
¶ Response options: 1 – None, 2 – 1, 3 – 2, 4 – 3, 5 – 4 or more

##### Relationship between Confidence and Attitudes

We undertook several steps to assess how the two novel items on confidence related to the six AHRQ SOPS 2.0-derived items on attitudes. At the level of individual nurse respondents, we used t-tests to compare the mean scores between each of the two confidence items and each of the six attitudes items using paired t-tests (12 t-tests total), as well as the mean scores for each of the two confidence items and the mean scores for the summary measure on attitudes (two t-tests). Next, we calculated correlation coefficients between each of the confidence items and each of the six individual items on attitudes (12 correlations).

Finally, in multivariable linear regression analyses at the level of the individual respondent, we predicted two confidence items (when to report, what to include) as a function of the summary measure on attitudes. Models included a fixed effects indicator for the nursing unit.

#### Main Analysis: Confidence, Attitudes, and Self-described Reporting by Nurses

Multivariable logistic regression analyses was used to predict each respondent’s self-described submission of any events in the prior six months (vs. none), as functions of their confidence in submitting incident reports (two individual items) and attitudes toward reporting culture (summary measure based on the average of the six items). Models included a fixed effects indicator for the nursing unit. Most respondents (>97%) completed the entire survey; respondents with missing items were excluded from the analysis.

#### Secondary Analyses: Confidence, Attitudes, and Reporting Practices on Nursing Units

Three sets of analyses were performed, each with a distinct outcome measure: (1) the observed incident reporting rate per 1,000 patient-days on the nursing unit, (2) the number of contributing work-system factors per report (unit-level average), and (3) the number of patient factors per report. In all three sets of analyses, the predictor variables included the composite measures (percent positive responses) for “Confidence in Reporting,” “Communication about Error,” and “Reporting Patient Safety Events” as well as unit-level averages for the blame-free culture. To test for associations between each outcome and predictor, we used Spearman’s rank correlation coefficient, with 95% confidence intervals calculated using bootstrapping with 1000 replicates. These associations are also visually presented with smoothed conditional means using locally estimated scatterplot smoothing (loess).

Analyses were performed using R software (v 4.4.3)^38^ with two-sided tests at a significance level of 0.05.

Human Subjects Protections: The institutional human subjects’ review board (IRB) approved this study (STUDY00001025). Informed consent was waived for the reuse of existing data sources, and required for nurse surveys.

## RESULTS

### Descriptive Characteristics

**Table 1** describes study nursing units. Most were floor units (60%) treating primarily adult patients (90%). About half (55%) provided medical care, with most of the remaining units (30%) focused on surgical or medical/surgical care, with a small number of units in obstetrics and peripartum care (10%).

A total of 2,160 nurses were sent the survey, of which 651 responded (30.1%). Individual unit response rates ranged by unit (18.5%-51.0%), with seven of the 20 units having response rates of greater than 30%.

#### Confidence in Submitting Incident Reports

Individual nurses were generally moderately to very confident in completing incident reports (**Table 2**), including when to report (mean = 3.6 out of 5, standard deviation [SD] = 0.86) and confidence in what to include (3.5, 0.91).

At the level of the nursing unit, results were similar (median percent positive responses = 60.7%, range: 31.0%-72.2%).

#### Attitudes Toward Reporting Culture

Individual nurses’ attitudes towards reporting culture were largely positive (mean on summary measure=4.20 out of 5).

At the level of the nursing unit, nurses reported generally favorable attitudes for the composite measure Communication about Errors (median = 75.6%, range: 32.2%-98.0%), the individual blame-free culture item (median = 79.4%, range: 41.0%-96.2%), and the composite measure Reporting Patient Safety Events (median = 67.9%, range: 37.9%-88.3%).

#### Practice of Incident Reporting

Among individual survey respondents, 522 (80.2%) submitted no reports, 82 (12.6%) submitted one report, 30 (4.6%) submitted two, 10 (1.6%) submitted three, and 7 (1.1%) submitted four or more reports in the preceding six months.

Using hospital incident reporting data, we identified 755 eligible reports addressing medication safety events, with rates of 0.46-27.1 reports per 1,000 patient-days across nursing units (mean=6.86, SD=7.25).

### Analysis of Survey-derived Variables at Respondent Level

#### Attitudes Toward Reporting Culture

The six individual items in the AHRQ SOPS 2.0 were highly correlated (ranging from 0.28-0.69 for pair-wise comparisons between items). In the factor analysis, loadings ranged from 0.566-0.835 across one factor, explaining 52.5% of the variation among the individual items (see **Appendix Table 2**). Two and three-factor specifications were inferior to the one factor specification as the one-factor specification had no single item included in multiple factors and was thus more interpretable.

#### Relationship between Confidence and Attitudes

In the 12 unadjusted t-tests, the sample mean for each individual confidence item was statistically lower than the sample mean scores for each individual attitude item (all p<0.001). Similarly, in the two unadjusted t-tests, the sample mean for each confidence item was lower than the summary measure that averaged the six attitude items (p<0.001).

Attitudes towards reporting culture were weakly correlated with confidence in reporting (see **Table 3**), with correlation coefficients of 0.17-0.29 between individual items. All 12 correlations were significant (all p<0.001), indicating that more favorable attitudes were associated with greater confidence for all items.

**Table 3:** Correlations between Individual Nurses’ Confidence in Submitting Incident Reports and Attitudes Toward Incident Reporting Culture.

|  |  | **Confidence in Submitting<br>Incident Reports** |  |
|  |  | **When to Report** | **What to Include** |
|---|---|---|---|
| **Attitudes Toward Reporting Culture: Individual Items** \* |  | **Correlation Coefficient (p-value)** |  |
| **Items on Communication About Error:** |  |  |  |
|  | Nurses are informed about errors that happen in this unit. | 0.201 (p<0.001) | 0.234 (p<0.001) |
|  | When errors happen in this unit, nurses discuss ways to prevent them from happening again. | 0.190 (p<0.001) | 0.232 (p<0.001) |
|  | In this unit, nurses are informed about changes that are made based on incident reports. | 0.173 (p<0.001) | 0.218 (p<0.001) |
| **Items on Reporting Patient Safety Events:** |  |  |  |
|  | When a mistake is caught and corrected before reaching the patient, how often is this reported using the incident reporting system? | 0.237 (p<0.001) | 0.227 (p<0.001) |
|  | When a mistake reaches the patient and could have harmed the patient, but did not, how often is this reported using the incident reporting system? | 0.194 (p<0.001) | 0.202 (p<0.001) |
| **Item on Blame-free Culture:** When staff make errors, this unit focuses on learning rather than blaming individuals. |  | 0.172 (p<0.001) | 0.171 (p<0.001) |
|  |  | **β Coefficient<br>(standard error, p-value)** |  |
| **Attitudes Toward Reporting Culture: Summary Measure (Independent Variable) †** |  | 0.298<br>(0.036, p<0.001) | 0.304<br>(0.037, p<0.001) |

**Notes**:
\* Items adapted from Agency for Healthcare Research and Quality (AHRQ) Survey on Patient Safety for Hospitals, Version 2.0 (SOPS 2.0) <sup>31</sup> Higher scores indicate more positive responses
† Summary of items above, based on average of each of the six items

In regression analyses at the level of individual nurse respondents, the summary measure for attitude (independent variable) was positively associated with nurses’ confidence in *when to report* [ϐ=0.30, standard error (SE)= 0.036, p<0.001] and *what to include* (ϐ=0.30, SE=0.037, p<0.001) (dependent variables, see **Table 3**). Each one-unit increase in attitudes towards incident reporting (on the 5-point scale) was associated with a 0.30-unit increase in both *confidence in when to report* and in *confidence in what to include* (a 6.0% increase relative to the five-point rating scale).

### Main Analysis: Confidence, Attitudes, and Self-described Reporting by Nurses

In logistic regression analyses at the level of individual nurse respondents, self-described submission of an event report in the prior six months (dependent variable) was associated with confidence in both *when to report* (independent variable, odds ratio (OR)=1.38, 95% confidence interval (CI): 1.08-1.76, p=0.009) and *what to include* (OR=1.40, 95% CI: 1.12-1.76, p=0.004). A one-unit increase (on a 5-point scale) in *confidence in when to report* was associated with 38% greater odds of submitting at least one incident report, while a one-unit increase in *confidence in what to include* was associated with 40% greater odds of submitting an incident report.

In contrast, the summary measure of *attitudes toward reporting culture* (independent variable) was not associated with self-described reporting (dependent variable, OR=0.90, 95% CI: 0.72-1.13, p=0.374).

### Secondary Analyses: Confidence, Attitudes, and Reporting Practices on Nursing Units

At the level of the nursing unit (N=20), we did not detect associations between observed reporting practices based on incident reporting data (dependent variables) and the composite measures for Confidence in Reporting, Communication About Error, or Reporting Patient Safety Events; or the blame-free culture item (independent variables). Reporting practices included incident reporting rates per 1,000 patient-days, numbers of contributing work-system factors per report, and numbers of patient factors per report (see **Appendix Table 3 and Appendix Figures 1-3**).

**Figure 1:**
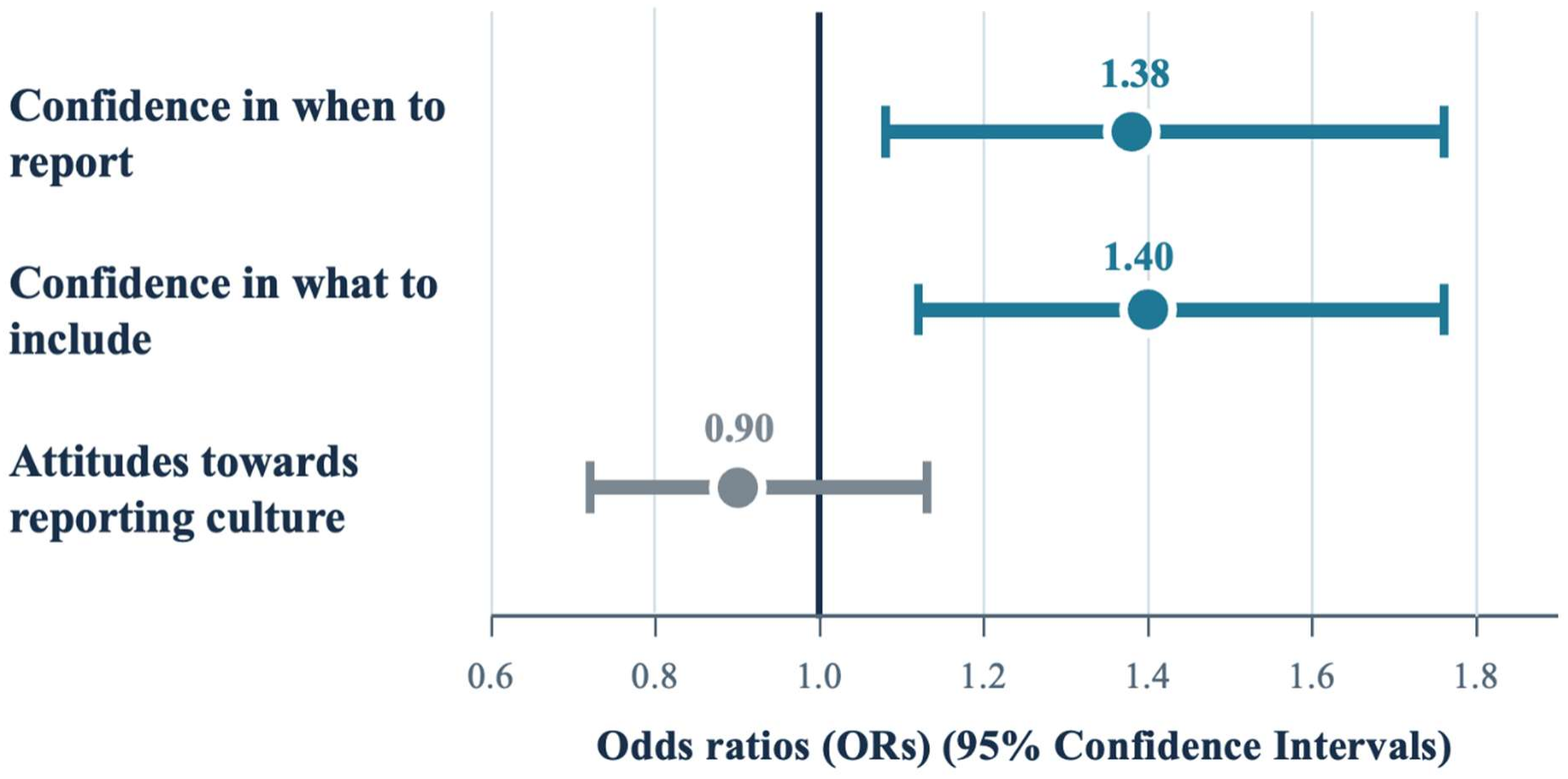
Main Analysis: Multivariable Associations Between Individual Nurses’ Confidence in Submitting Incident Reports (Two Individual Items) or Attitudes Toward Incident Reporting Culture (Summary of Six Items) and Their Self-described Submission of At Least One Incident Report in the Six Months Before the Survey

## DISCUSSION

In this study, we developed and evaluated a novel dimension of the culture of patient safety on hospital nursing units: confidence in submitting medication-related incident reports, including when to submit a report and what information to include in the report narrative section. This dimension represents a distinct concept because scores on both confidence items were significantly less favorable than and only moderately correlated with scores on six widely used items on nurses’ attitudes toward incident reporting culture. Moreover, confidence in submitting incident reports exhibited evidence of convergent construct validity, based on the associations we detected with self-described reporting rates. Specifically, nurses’ confidence in when to report a medication safety event or what information to include was associated with 38-40% greater odds of reporting an incident report in the prior six months. Nurses’ attitudes toward reporting culture were not associated with self-described reporting practices, however.

In contrast to a large body of prior literature on barriers to and unfavorable perceptions of incident reporting among nurses, ^14–18^ nurses in our study generally had very positive attitudes towards the incident reporting culture on their nursing unit (mean score 4.2 on a scale of 5), particularly around communication about error and the value of reporting near misses and no-harm events. Moreover, contrary to previous studies, nurses surveyed in our analyses generally perceived that their nursing unit had a blame-free culture.^18, 38^ Despite these generally positive attitudes, actual reporting rates and report quality (information on contributing work-system factors) remained low, suggesting that favorable perceptions alone are insufficient to drive reporting behavior.^39^ Only 20% of nurses said that they had submitted an incident report in the prior six months. The underreporting of incidents, particularly near-misses, reduces the information that can be learned to support improvement efforts.^14, 40, 41^ Our results suggest that patient safety interventions focused solely on improving attitudes toward reporting culture are probably insufficient to improve reporting practices.

Given the observational, cross-sectional nature of our study design, we cannot be sure whether greater confidence in submitting incident reports led to more reporting. The converse is equally plausible: having the experience of submitting an incident report in the preceding six months may increase nurses’ confidence in their ability to do so again in the future. Our team has designed and is completing testing of a multifaceted intervention that includes training to improve knowledge and skills in when and what to report. This intervention also addresses other structural barriers to reporting, including lack of feedback to staff following report submission.^43^ Evidence from prior studies suggests that meaningful improvements in reporting have required a combination of strategies, including streamlined electronic reporting tools, real-time or automated feedback loops, and ongoing unit-level discussions to close the loop on submitted reports.^43, 44^

Finally, these findings have potential implications for researchers, hospital leaders, and policymaking bodies that survey nurses and other hospital staff about the culture of patient safety. In this context, culture is often defined as, “The product of individual and group values, attitudes, perceptions, competencies and patterns of behaviour that determine the commitment to, and the style and proficiency of, an organization’s health and safety management.”^19^ Our work shows that confidence in reporting is an important, overlooked dimension related to competence, particularly with regard to understanding incident reporting practices. Future work is needed to better understand this dimension before changes would be warranted in existing survey instruments. For example, version 1.0 of the AHRQ SOPS underwent psychometric testing with 50,513 staff from 2,267 clinical units in 331 U.S. hospitals.^23^

Generalizability is uncertain because this study was set at a single hospital and limited to medication safety. We cannot rely on prior evidence of validity and reliability for the six AHRQ SOPS version 2.0 items on attitudes toward incident reporting culture because we extracted them from the full survey and adapted them; therefore, using our own study dataset, we examined their factor structure. Additionally, the survey response rate was 30%, which raises the potential for response bias. Clinicians generally have low survey participation rates, so we used multiple strategies including a lottery for a popular electronic device, distributing surveys during slower times of the nursing shifts, offering snacks along with the survey, minimizing survey length, and highlighting the study goals of improving safety culture and addressing nursing concerns.^45, 46^ Because surveys were short, the main analyses did not adjust for respondent characteristics. Items related to confidence differed from those on attitudes in that the former focused on the individual clinician’s confidence whereas the latter focused on the clinician’s attitudes about typical conditions on their nursing unit. Although secondary analyses did not find that nurses’ aggregate confidence and attitudes were associated with objectively observed incident reporting practices, these analyses had limited power (N=20 nursing units).

## Conclusion

Confidence in submitting incident reports, including when to submit a report and what to include in the report narrative section, is a novel and potentially important dimension of the culture of patient safety on hospital nursing units. Future work is needed to assess the value of adding confidence to surveys on hospitals’ culture of patient safety and of increasing nurses’ confidence and skill in when to report and what information to include.

## Funding

Agency for Healthcare Research and Quality (1R01HS027455).

## Competing Interests

Study investigators have copyrighted materials resulting from this work. Dr. Nuckols and Dr. Coleman also receive funding from NIH/NCATS (UL1TR001881). Dr. Berdahl is also supported by an AHRQ K08 Career Development Award (K08HS029534).

## Data Availability

Study data include sensitive confidential information from study sites; therefore, data sharing is not feasible.

## Acknowledgements

We are grateful for the partnership and assistance of David Marshall, Rita Shane, Anita Gerard (senior administrators in nursing and pharmacy); Jennifer Astasio, Maranatha Ayodele, Rebecca Burr, Romina Kim, Robert Matthews, Jennifer Poole, Shabnam Pourhassani, Aryabod Razipour, Jane Xu (implementation champions); Laura Daniels, Oscar Abarca, Pamela De La Cruz, Rowena Pratap, Kristoffer Alberto, Luba Tashlyk, Carol Mention, Saisunee Vongkavivathanakul, Jimmy Nguyen, Melanie Barone, Kimako Desvignes, Herson Portillo, Teresa Tandoc, Ann Gilligan, Alice Chan, Maureen Chin (nursing unit leaders); Matthew Grissinger, Rollin J. (Terry) Fairbanks, Patricia McGaffigan, Nancy Dunton, Robert Imhoff (external advisors); Connie Ulrich (data and safety monitor); Karen Kaiser, Sara McCleskey, Joshua Pevnick, Xi Zhu (technical advice); nurses on study nursing units (4NW, 3NW, 5N, 5SCCT, 6N, 6S, 3SE/SW, 4SE/SW, 7E/7NW, 2SCCT, 4N-SCCT/6-SCCT, 4S-SCCT, 4NE); Annette Bell, Grace Rangel, Maxim Ptacek (support staff).

## MeSH Terms

Patient safety, Risk management (includes incident reporting), Ergonomics (includes human factors engineering), Medication errors, Hospitals, Nursing care

## Trial Registration

ClinicalTrials.gov Number NCT05381441

## Ethical Disclosure

The Cedars-Sinai Institutional Review Board (IRB) approved this research (STUDY00001025). The IRB considered the intervention to be quality improvement work, and the data collection activities to be human subjects’ research. Informed consent was obtained from nurse survey respondents.

## Public Involvement Statement

This research project received ongoing input and feedback from external experts in medication safety, incident reporting, patient safety in hospitals, nursing quality of care, nursing research ethics. This included representatives of the Institute for Safe Medication Practices (ISMP) and the Hospital Quality Institute (HQI), two Patient Safety Organizations designated by the Agency for Healthcare Research and Quality (AHRQ).

## Conference Presentation

Planning to submit to annual meetings of Society of General Internal Medicine, Society of Hospital Medicine, and AcademyHealth.

## Notes

### Clinical Trial

ClinicalTrials.gov Number NCT05381441

### Clinical Protocols

https://clinicaltrials.gov/study/NCT05381441

doi:10.1016/j.conctc.2023.101192

### Author Declarations

Ethics committee/IRB of Cedars-Sinai Medical Center gave ethical approval for this work.

## References

1. Evans SM, Berry JG, Smith BJ, et al. Attitudes and barriers to incident reporting: A collaborative hospital study. Quality and Safety in Health Care. 2006;doi:10.1136/qshc.2004.012559

2. Pronovost P, Weast B, Rosenstein B, et al. Implementing and Validating a Comprehensive Unit-Based Safety Program. Journal of Patient Safety. 03/01 2005;1:33–40. doi:10.1097/01209203-200503000-00008

3. Singer SJ, Falwell A, Gaba DM, Baker LC. Patient safety climate in US hospitals: variation by management level. Med Care. Nov 2008;46(11):1149–56. doi:10.1097/MLR.0b013e31817925c1

4. Burlison JD, Quillivan RR, Kath LM, et al. A Multilevel Analysis of U.S. Hospital Patient Safety Culture Relationships With Perceptions of Voluntary Event Reporting. J Patient Saf. Sep 2020;16(3):187–193. doi:10.1097/pts.0000000000000336

5. DiCuccio MH. The Relationship Between Patient Safety Culture and Patient Outcomes: A Systematic Review. J Patient Saf. Sep 2015;11(3):135–42. doi:10.1097/pts.0000000000000058

6. Woods D. Improving the reporting and analysis of incidents. *Enhancing Patient Safety and Reducing Errors in Health Care*, Chicago. 1999;

7. Cohen TN, Francis SE, Wiegmann DA, Shappell SA, Gewertz BL. Using HFACS-Healthcare to Identify Systemic Vulnerabilities During Surgery. American Journal of Medical Quality. 2018:1062860618764316.

8. Nuckols TK, Bell DS, Paddock SM, Hilborne LH. Contributing factors identified by hospital incident report narratives. Qual Saf Health Care. Oct 2008;17(5):368–72. doi:10.1136/qshc.2007.023721

9. Nuckols TK, Bell DS, Paddock SM, Hilborne LH. Comparing process- and outcome-oriented approaches to voluntary incident reporting in two hospitals. Joint Commission journal on quality and patient safety. Mar 2009;35(3):139–45.

10. Cullen DJ, Bates DW, Small SD, Cooper JB, Nemeskal AR, Leape LL. The incident reporting system does not detect adverse drug events: a problem for quality improvement. The Joint Commission journal on quality improvement. 1995;doi:10.1016/S1070-3241(16)30180-8

11. Goekcimen K, Schwendimann R, Pfeiffer Y, Mohr G, Jaeger C, Mueller S. Addressing Patient Safety Hazards Using Critical Incident Reporting in Hospitals: A Systematic Review. J Patient Saf. Jan 1 2023;19(1):e1–e8. doi:10.1097/pts.0000000000001072

12. Kepner S JR. Patient Safety Trends in 2023: An Analysis of 287,997 Serious Events and Incidents From the Nation’s Largest Event Reporting Database. Patient Safety. 2024;6(1)doi:10.33940/001c.116529

13. Hamed MMM, Konstantinidis S. Barriers to Incident Reporting among Nurses: A Qualitative Systematic Review. West J Nurs Res. May 2022;44(5):506–523. doi:10.1177/0193945921999449

14. Lawton R, Parker D. Barriers to incident reporting in a healthcare system. Qual Saf Health Care. Mar 2002;11(1):15–8. doi:10.1136/qhc.11.1.15

15. Kingston MJ, Evans SM, Smith BJ, Berry JG. Attitudes of doctors and nurses towards incident reporting: a qualitative analysis. Med J Aust. Jul 5 2004;181(1):36–9. doi:10.5694/j.1326-5377.2004.tb06158.x

16. Mitchell I, Schuster A, Smith K, Pronovost P, Wu A. Patient safety incident reporting: A qualitative study of thoughts and perceptions of experts 15 years after ‘To Err is Human’. BMJ Quality and Safety. 2016;doi:10.1136/bmjqs-2015-004405

17. Hewitt T, Chreim S, Forster A. Sociocultural Factors Influencing Incident Reporting Among Physicians and Nurses: Understanding Frames Underlying Self- and Peer-Reporting Practices. J Patient Saf. Sep 2017;13(3):129–137. doi:10.1097/pts.0000000000000130

18. Woo MWJ, Avery MJ. Nurses’ experiences in voluntary error reporting: An integrative literature review. Int J Nurs Sci. Oct 10 2021;8(4):453–469. doi:10.1016/j.ijnss.2021.07.004

19. Churruca K, Ellis LA, Pomare C, et al. Dimensions of safety culture: a systematic review of quantitative, qualitative and mixed methods for assessing safety culture in hospitals. BMJ Open. Jul 27 2021;11(7):e043982. doi:10.1136/bmjopen-2020-043982

20. Kyriakeli G, Georgiadou A, Symeonidou A, Tsimtsiou Z, Dardavesis T, Kotsis V. Patient Safety Culture Among Nurses in Hospital Settings Worldwide: A Systematic Review and Meta-Analysis. Joint Commission journal on quality and patient safety. May 2025;51(5):350–360. doi:10.1016/j.jcjq.2025.01.007

21. Okuyama JHH, Galvao TF, Silva MT. Healthcare Professional’s Perception of Patient Safety Measured by the Hospital Survey on Patient Safety Culture: A Systematic Review and Meta-Analysis. ScientificWorldJournal. 2018;2018:9156301. doi:10.1155/2018/9156301

22. Reis CT, Paiva SG, Sousa P. The patient safety culture: a systematic review by characteristics of Hospital Survey on Patient Safety Culture dimensions. Int J Qual Health Care. Nov 1 2018;30(9):660–677. doi:10.1093/intqhc/mzy080

23. Sorra JS, Dyer N. Multilevel psychometric properties of the AHRQ hospital survey on patient safety culture. BMC health services research. Jul 8 2010;10:199. doi:10.1186/1472-6963-10-199

24. Waterson P, Carman EM, Manser T, Hammer A. Hospital Survey on Patient Safety Culture (HSPSC): a systematic review of the psychometric properties of 62 international studies. BMJ Open. Sep 4 2019;9(9):e026896. doi:10.1136/bmjopen-2018-026896

25. von Elm E, Altman DG, Egger M, Pocock SJ, Gøtzsche PC, Vandenbroucke JP. The Strengthening the Reporting of Observational Studies in Epidemiology (STROBE) statement: guidelines for reporting observational studies. Ann Intern Med. Oct 16 2007;147(8):573–7. doi:10.7326/0003-4819-147-8-200710160-00010

26. Ogrinc G, Davies L, Goodman D, Batalden P, Davidoff F, Stevens D. SQUIRE 2.0 (Standards for QUality Improvement Reporting Excellence): revised publication guidelines from a detailed consensus process. BMJ Qual Saf. Dec 2016;25(12):986–992. doi:10.1136/bmjqs-2015-004411

27. Cohen TN, Nuckols TK, Berdahl CT, et al. Training Hospital Nurses to Write Detailed Narratives and Describe Contributing Factors in Incident Reports: The SAFER Education Program. Joint Commission journal on quality and patient safety. Apr 2025;51(4):305–311. doi:10.1016/j.jcjq.2025.01.002

28. Berdahl CT, Henreid AJ, Cohen TN, et al. Comparing the Safety Action Feedback and Engagement (SAFE) Loop with an established incident reporting system: Study protocol for a pragmatic cluster randomized controlled trial. Contemp Clin Trials Commun. Oct 2023;35:101192. doi:10.1016/j.conctc.2023.101192

29. Nuckols TK. Clinical Trial Protocol: A Cluster Randomized Controlled Trial Comparing the Safety Action Feedback and Engagement (SAFE) Loop With an Established Incident Reporting System, ClinicalTrials.gov ID NCT05381441. 2022. Accessed 2022/02/17/. https://clinicaltrials.gov/study/NCT05381441

30. RLDatix. Datrix Limited. https://www.rldatix.com/en-nam/

31. Agency for Healthcare Research and Quality. Survey on Patient Safety (SOPS): Hospital Survey. 2022. March 2025. https://www.ahrq.gov/sops/surveys/hospital/index.html

32. Tyler ER YO, Fan L, Ji S, Kirchner J, Yount ND, Sorra J,. Surveys on Patient Safety Culture® (SOPS®) Hospital Survey 2.0: 2024 User Database Report.. 2024. November 2024.

33. Shappell S, Wiegmann D. The Human Factors Analysis and Classification System-HFACS. 2000.

34. Nuckols TK, Bell DS, Paddock SM, Hilborne LH. Contributing factors identified by hospital incident report narratives. BMJ Quality & Safety. 2008;17(5):368–372.

35. Harris PA, Taylor R, Minor BL, et al. The REDCap consortium: Building an international community of software platform partners. J Biomed Inform. Jul 2019;95:103208. doi:10.1016/j.jbi.2019.103208

36. Harris PA, Taylor R, Thielke R, Payne J, Gonzalez N, Conde JG. Research electronic data capture (REDCap)—A metadata-driven methodology and workflow process for providing translational research informatics support. Journal of Biomedical Informatics. 2009/04/01/ 2009;42(2):377–381. 10.1016/j.jbi.2008.08.010

37. Ferguson E, Cox T. Exploratory Factor Analysis: A Users’ Guide. International Journal of Selection and Assessment. 1993;1(2):84–94. doi:10.1111/j.1468-2389.1993.tb00092.x

38. R: A language and environment for statistical computing. R Foundation for Statistical Computing; 2025.

39. Fung WM, Koh SS, Chow YL. Attitudes and perceived barriers influencing incident reporting by nurses and their correlation with reported incidents: A systematic review. JBI Libr Syst Rev. 2012;10(1):1–65. doi:10.11124/jbisrir-2012-44

40. Mahmoud HA, Thavorn K, Mulpuru S, et al. Barriers and facilitators to improving patient safety learning systems: a systematic review of qualitative studies and meta-synthesis. BMJ Open Qual. Apr 2023;12(2)doi:10.1136/bmjoq-2022-002134

41. Pham JC, Girard T, Pronovost PJ. What to do with healthcare incident reporting systems. J Public Health Res. Dec 1 2013;2(3):e27. doi:10.4081/jphr.2013.e27

42. Woodier N, Burnett C, Moppett I. The Value of Learning From Near Misses to Improve Patient Safety: A Scoping Review. J Patient Saf. Jan 1 2023;19(1):42–47. doi:10.1097/pts.0000000000001078

43. Anderson JE, Kodate N, Walters R, Dodds A. Can incident reporting improve safety? Healthcare practitioners’ views of the effectiveness of incident reporting. Int J Qual Health Care. Apr 2013;25(2):141–50. doi:10.1093/intqhc/mzs081

44. Howell AM, Burns EM, Bouras G, Donaldson LJ, Athanasiou T, Darzi A. Can Patient Safety Incident Reports Be Used to Compare Hospital Safety? Results from a Quantitative Analysis of the English National Reporting and Learning System Data. PLoS One. 2015;10(12):e0144107. doi:10.1371/journal.pone.0144107

45. Stavropoulou C, Doherty C, Tosey P. How Effective Are Incident-Reporting Systems for Improving Patient Safety? A Systematic Literature Review. Milbank Q. Dec 2015;93(4):826–66. doi:10.1111/1468-0009.12166

46. Burns KEA, Kho ME. How to assess a survey report: a guide for readers and peer reviewers. Cmaj. Apr 7 2015;187(6):E198–e205. doi:10.1503/cmaj.140545

47. VanGeest JB, Johnson TP, Kapousouz E. Monetary Incentives in Clinician Surveys: An Analysis and Systematic Review With a Focus on Establishing Best Practices. Eval Health Prof. Jun 2025;48(2):256–276. doi:10.1177/01632787241295794

