## Appendix for "Confidence in submitting incident reports: a missing dimension in the assessment of patient safety culture"

**Appendix Table 1**: **Items, Scoring, and Associated Composite Measures for Survey of Nurses**

| Item Stem | Composite or Item | Scoring |
| --- | --- | --- |
| Nurses are informed about errors that happen in this unit. | Communication About Error Composite | Response Options:<br>1 – Never<br>2 – Rarely<br>3 – Sometimes<br>4 – Most of the time<br>5 – Always<br>6 – Does not apply or don’t know |
| When errors happen in this unit, nurses discuss ways to prevent them from happening again. | Communication About Error Composite | |
| In this unit, nurses are informed about changes that are made based on incident reports. | Communication About Error Composite | |
| When staff make errors, this unit focuses on learning rather than blaming individuals. | Blame-free Culture Item | |
| When a mistake is caught and corrected before reaching the patient, how often is this reported using the incident reporting system? | Reporting Patient Safety Events Composite | |
| When a mistake reaches the patient and could have harmed the patient, but did not, how often is this reported using the incident reporting system? | Reporting Patient Safety Events Composite | |
| How confident are you in knowing when to complete an incident report for a medication safety event? | Confidence in Reporting Composite | Consider the following questions related to completing an incident report for a medication safety event.<br>Response Options:<br>1 – Not at all confident<br>2 – Slightly confident<br>3 – Moderately confident<br>4 – Very confident<br>5 – Extremely confident |
| How confident are you in knowing what information to include when completing an incident report for a medication safety event? | Confidence in Reporting Composite | |
| In the last 6 months, how many medication safety events have you personally reported via the incident reporting system? | N/A – Outcome | 1 – None<br>2 – 1<br>3 – 2<br>4 – 3<br>5 – 4 or more |

**Notes:** To derive composite measures, (1) Identify respondents to the survey overall. Exclude non-respondents, (2) For an individual item of interest, (2.1) Identify and count responses. Exclude those with missing responses and does not apply/do not know responses to that item, (2.2) Identify and count positive responses, (2.3) Calculate the percent positive response as the count of positive responses divided by the total count of responses; (3) To calculate the composite measure, average the percent positive scores for each item included in the composite measure.

**Appendix Table 2: Exploratory Factor Loading for Six AHRQ SOPS version 2.0-derived Culture of Safety Items using One, Two, and Three Factor Specifications**

| Individual Items on Attitudes Toward Reporting Culture | Single Factor | Two Factor | Two Factor | Three Factor | Three Factor | Three Factor |
| --- | --- | --- | --- | --- | --- | --- |
| Nurses are informed about errors that happen in this unit | 0.809 | 0.751 | | 0.845 | | |
| When errors happen in this unit, nurses discuss ways to prevent them from happening again | 0.852 | 0.954 | | 0.897 | | |
| In this unit, nurses are informed about changes that are made based on incident reports | 0.813 | 0.742 | | 0.719 | | |
| When staff make errors, this unit focuses on learning rather than blaming individuals | 0.615 | 0.515 | | 0.422 | | 0.316 |
| When a mistake is caught and corrected before reaching the patient, how often is this reported using the incident reporting system? | 0.627 | | 0.851 | | 0.854 | |
| When a mistake reaches the patient and could have harmed the patient, but did not, how often is this reported using the incident reporting system? | 0.566 | | 0.748 | | 0.761 | |
| **Factor loadings** | 3.134 | 2.290 | 1.323 | 2.215 | 1.348 | 0.153 |
| **Proportion of Variation Explained** | 0.522 | 0.382 | 0.220 | 0.369 | 0.225 | 0.026 |
| **Cumulative Variation Explained** | 0.522 | | 0.602 | | 0.619 | |

**Appendix Table 3: Secondary Analysis: Correlations between Nurses’ Self-reported Confidence and Attitudes with Objectively Observed Reporting Practices at the Nursing Unit Level**

| | **Objectively Observed Variables** | | |
|---|---|---|---|
| **Survey Variables** | **Rate of incident reports/1,000 patient-days** | **Mean number of work-system factors per report** | **Mean number of patient factors per report** |
| **Confidence in Submitting Incident Reports,<br>Correlation Coefficient (95% Confidence Interval; p-value)** | | | |
| Confidence in Reporting Composite | -0.153<br>(-0.567, 0.287; p=0.52) | -0.112<br>(-0.53, 0.347; p=0.64) | -0.327<br>(-0.673, 0.083; p=0.16) |
| **Attitudes Toward Incident Reporting Culture,<br>Correlation Coefficient (95% Confidence Interval; p-value)** | | | |
| Blame-Free Culture Item | 0.177<br>(-0.331, 0.610; p=0.46) | -0.053<br>(-0.473, 0.408; p=0.82) | -0.158<br>(-0.617, 0.358; p=0.51) |
| Communication About Error Composite | -0.119<br>(-0.604, 0.359; p=0.62) | -0.14<br>(-0.571, 0.268; p=0.56) | -0.215<br>(-0.633, 0.264; p=0.36) |
| Reporting Patient Safety Events Composite | 0.322<br>(-0.209, 0.722; p=0.17 | 0.218<br>(-0.206, 0.603; p=0.35) | -0.242<br>(-0.624, 0.178; p=0.30) |

**Appendix Figure 1: Secondary Analysis:** Associations at the Nursing Unit Level between Nurses’ Confidence in Submitting Incident Reports (Composite Measure) or Attitudes Toward Reporting Culture and Observed Medication-related Incident Reporting Rates

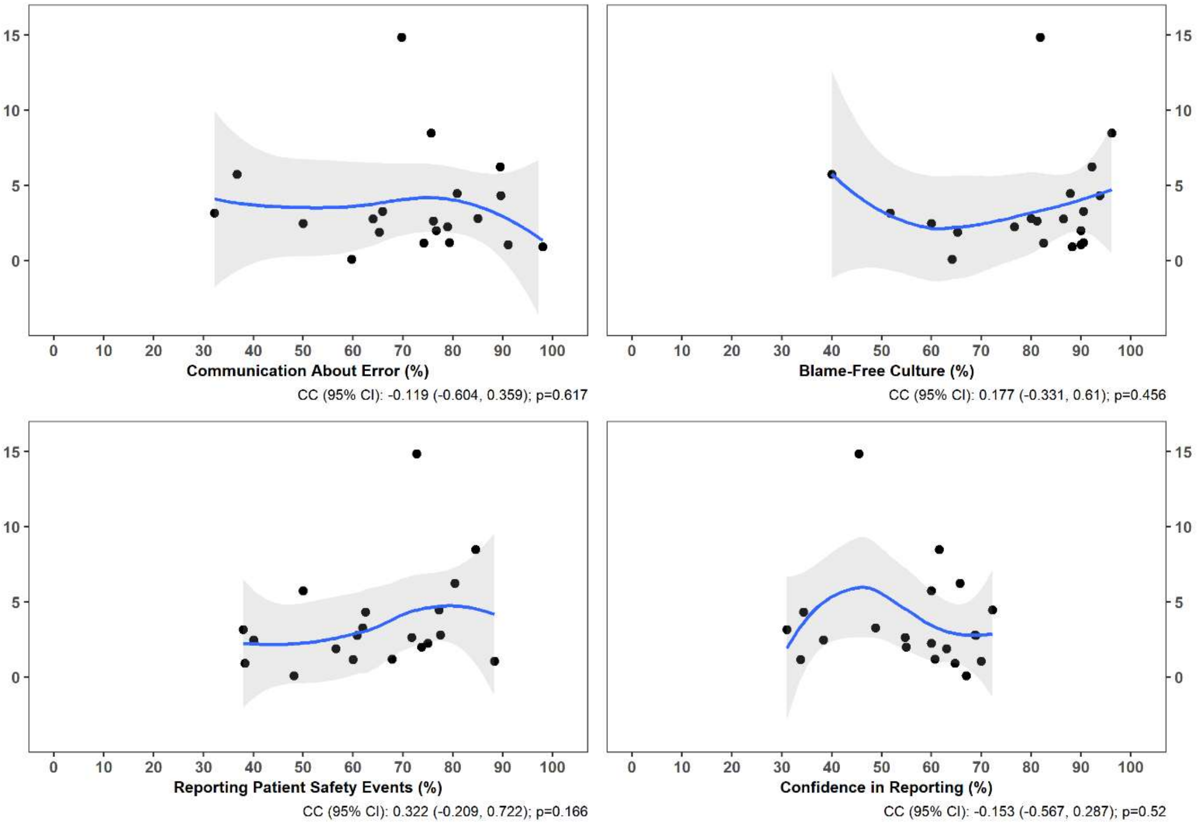

**Notes**: Blue curve (gray area) indicates a smoothed conditional mean using locally estimated scatterplot smoothing (loess) (95% CI), * Confidence in Reporting, Communication about Error, and Reporting Patient Safety Events are composite measures. Blame-free culture is an individual survey item. See **Methods**.

**Appendix Figure 2. Secondary Analysis:** Associations at the Nursing Unit Level between Nurses’ Confidence in submitting Incident Reports or Attitudes Toward Reporting Culture and Number of Contributing Work-System Factors per Report*

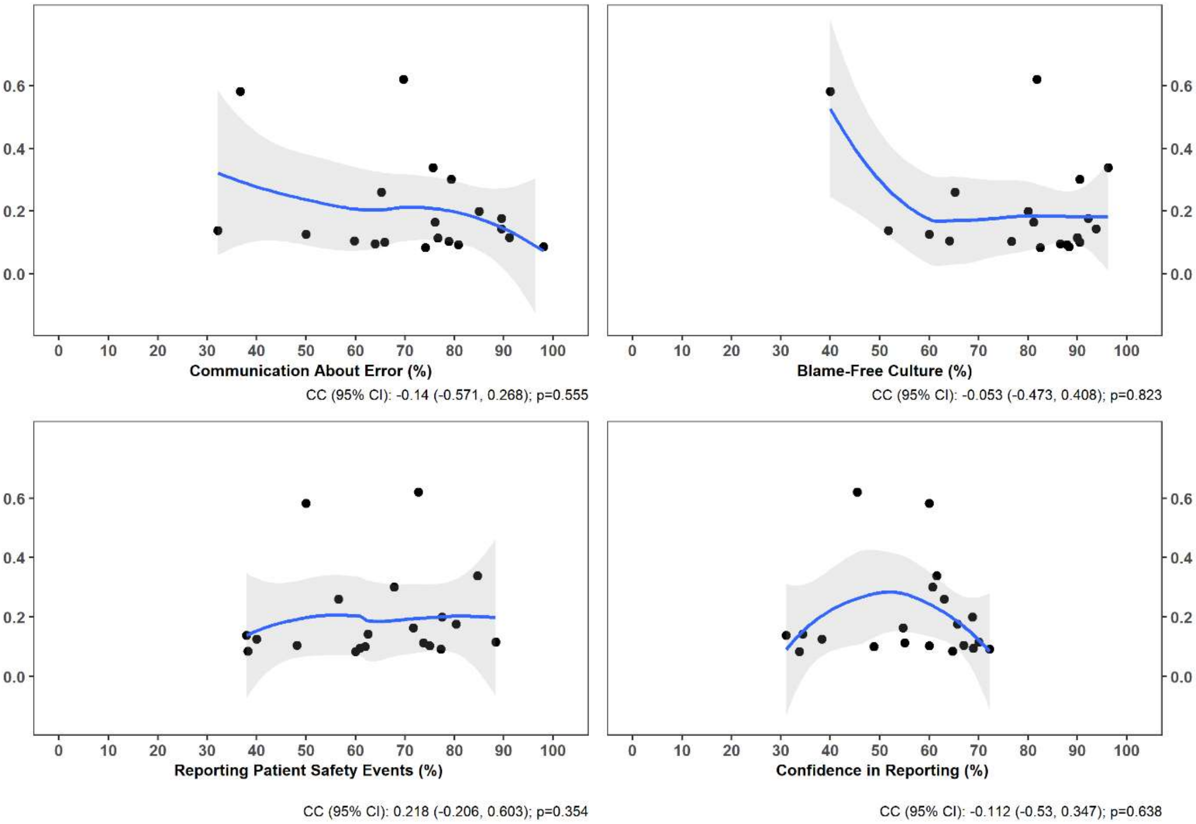

**Notes**: Blue curve (gray area) indicates a smoothed conditional mean using locally estimated scatterplot smoothing (loess) (95% CI). * Confidence in Reporting, Communication about Error, and Reporting Patient Safety Events are composite measures. Blame-free culture is an individual survey item. See **Methods.**

**Appendix Figure 3. Secondary Analysis:** Associations at the Nursing Unit Level between Nurses’ Confidence in submitting Incident Reports or Attitudes Toward Reporting Culture and Number of Patient Factors per Report*

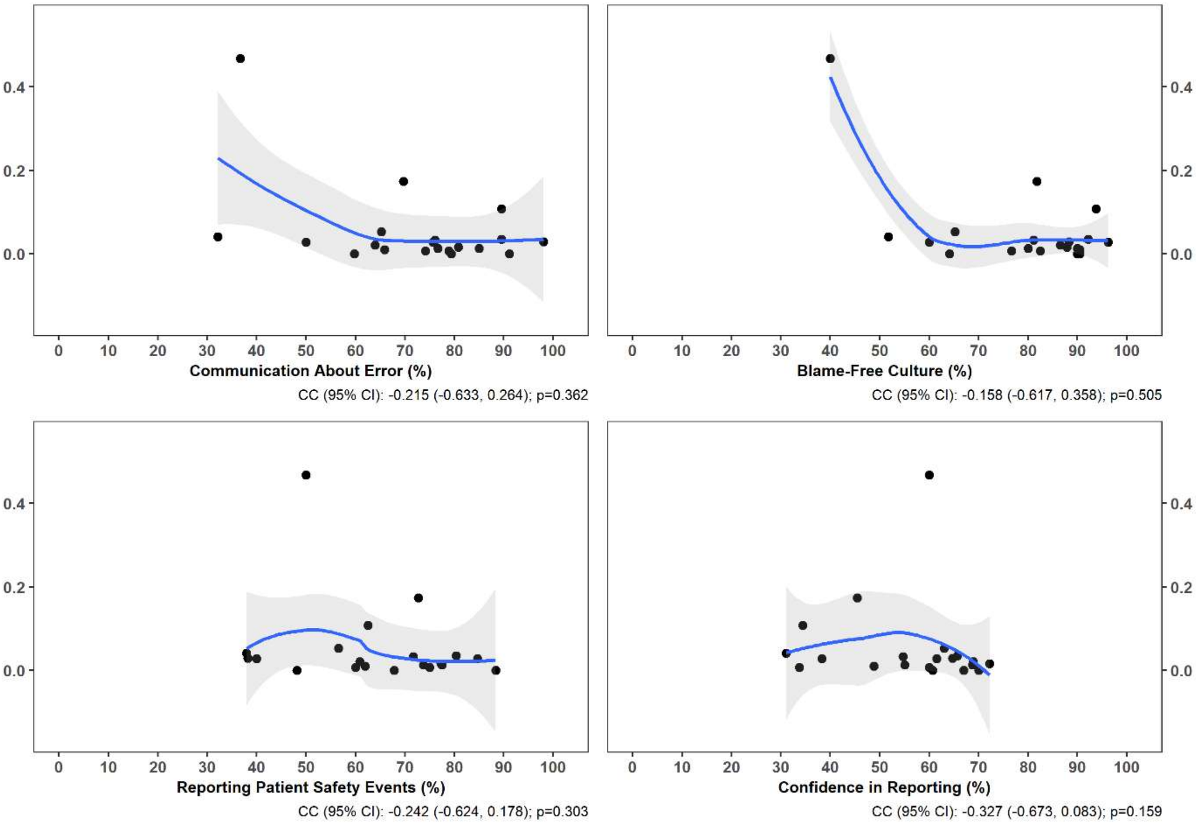

**Notes**: Blue curve (gray area) indicates a smoothed conditional mean using locally estimated scatterplot smoothing (loess) (95% CI). * Confidence in Reporting, Communication about Error, and Reporting Patient Safety Events are composite measures. Blame-free culture is an individual survey item. See **Methods.**
